# Developing a Routine Monitoring and Evaluation Framework for Health Benefit Package Revision: Experience from Iran

**DOI:** 10.64898/2026.12.03.26369477

**Authors:** Mojtaba Nouhi, Leon Bijlmakers, Rob Baltussen

## Abstract

**Introduction:** Monitoring and evaluation (M&E) of health benefit package revisions is critical to ensure that intended policy measures are adequately implemented and translate into improved health outcomes. Yet, few countries have institutionalized routine M&E framework to track and assess benefit package changes over time.

**Methods:** This study describes the design, implementation, and early results of a routine M&E framework for benefit package revision, developed and tested in Iran. Under the leadership of the Ministry of Health and Medical Education, an M&E framework was developed using a logic model and a set of performance indicators. A technical working group of 35 stakeholders refined the framework over six meetings. It was tested through an evaluation of the 2021 revision of the multiple sclerosis (MS) service package.

**Results:** The framework systematically covers inputs, processes, outputs, outcomes, and impacts of benefit package revision, with 36 indicators grouped across five themes: stakeholder involvement, transparency, institutionalization, disease control, and financial implications. Performance scores for the MS package ranged from 55% (disease control) to 94% (stakeholder involvement), with an overall score of 76%.

**Conclusion:** This study demonstrates the feasibility of implementing a routine M&E framework for benefit package revision in a middle-income country. It offers a practical approach for tracking performance, informing future revisions, and supporting progress towards universal health coverage.

## INTRODUCTON

Revising health benefit packages is a central strategy for governments aiming to achieve universal health coverage (UHC).^1^ However, it is increasingly recognized that the formal adoption of revised packages does not necessarily mean they are effectively implemented and health outcomes are realized. Implementation challenges - such as weak governance, insufficient provider alignment, and fragmented financing - often create a gap between policy intent and real-world impact.^2–6^ Monitoring and evaluation (M&E) frameworks are increasingly seen as essential tools to systematically track implementation and assess the effects of benefit package reforms.^7^

Yet, few countries have institutionalized such frameworks, and existing studies mostly provide one-off evaluations with limited scope for continuous learning and policy adjustment.^7^

The Ministry of Health and Medical Education (MoHME) in Iran periodically revises its health insurance benefit package (HIBP) as part of efforts to achieve UHC and ensure the financial sustainability of the health system.^8^ The HIBP covers secondary- and tertiary-level services with costs fully or partially covered by social health insurance agencies, and is complementary to the government-funded primary care package. In recent years, MoHME has revised packages for multiple sclerosis (MS) (2021), diabetes mellitus (2023), hypertension, breast cancer, and schizophrenia (2024), guided by the principles of evidence-informed deliberative processes (EDPs).^9–10^ These aim to enhance both the legitimacy of decisions and their alignment with societal and health system goals.

The MoHME has prioritized the design and implementation of a robust M&E framework. This study examines the development and application of such a framework in practice. It addresses the following research question: How can a routine M&E framework be designed and implemented to systematically assess the performance of HIBP revisions in Iran, and what insights does its application generate in the case of multiple sclerosis (MS)?

The study responds to recent calls for stronger and more comprehensive M&E approaches for benefit package design.^7^ It also builds on Barasa and colleagues’ integrated model of M&E, which combines attention to procedural standards with the achievement of intended outcomes—both considered essential to successful priority setting.^11^ To our knowledge, this is one of the first studies to apply a comprehensive framework in practice.

## METHODS

### M&E framework design

Under the leadership of the MoHME, the High Council for Health Insurance (HCHI) initiated and guided the design of the M&E framework. The HCHI drafted an initial version based on a logic model that maps the relationships between program inputs, processes, outputs, outcomes, and impacts. The concept of logic models emerged in the 1970s within the field of program evaluation and social sciences, aiming to improve the planning, implementation, and evaluation of programs. They provide a structured visual representation of how planned activities are expected to lead to desired results, supporting stakeholders in designing, implementing, and assessing services through explicit assumptions and a clear cause-effect pathway (Figure 1).^12^

**Figure 1.**
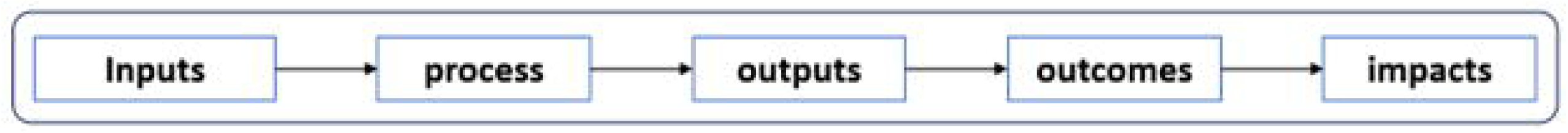
General framework of a logic model

Additionally, the HCHI compiled a long-list of 57 indicators based on a literature review, grouped into five themes considered more meaningful for interpretation than the sequential phases of the logic model. These themes were: stakeholder involvement, transparency, and institutionalization (reflecting procedural aspects of ’process’ and ’outputs’); and disease control and financial implications (reflecting consequential aspects of ’outcomes’ and ’impact’). The initial version of the framework was refined through discussions with international experts.

The HCHI established an M&E Technical Working Group (TWG) with 35 experienced stakeholders from key institutions, including MoHME, the Ministries of Economic Affairs and Welfare, IFDA, social insurance agencies, and the Iran Medical Council. Over 11 months, the group met six times to refine and operationalize the M&E framework.

Participants rated the importance and relevance of each indicator using a 5-point Likert scale (with ‘very poor’, ‘poor’, ‘moderate’, ‘high’, or ‘very high’ as response items). Indicators scoring moderate or higher on both criteria were retained; others were excluded. To assign weights, participants distributed 100 points across the five indicator dimensions and again across indicators within each dimension. Average scores were used to determine final weights.

### M&E framework implementation

The framework was tested through an evaluation of the revised MS service package. For each indicator, the HCHI defined key attributes, including a code, definition, weight, data requirements, methods, and reporting frequency (see Supplementary File A). Data responsibilities were assigned to relevant institutions; for example, the Iran Health Insurance agency extracted data on drug use, out-of-pocket payments, and budget allocations from its database. The HCHI secretariat coordinated data collection, provided guidance, and addressed stakeholder concerns. Data preparation took three months, after which the results were reviewed jointly with the TWG.

### Patient and public involvement

MS patient representatives participated in the technical working group for MS service package revision. They contributed to the development and interpretation of evidence, and to the draft recommendations of MS service package to the MoHME. MS patient representatives also participated in the interpretation of the M&E results of the MS service package revision.

## RESULTS

### The logic model of HIBP revision

The finalized logic model comprises the inputs, process, outputs, outcomes and impacts of HBP revision (Figure 2), all including several elements which are described below.

**Figure 2.**
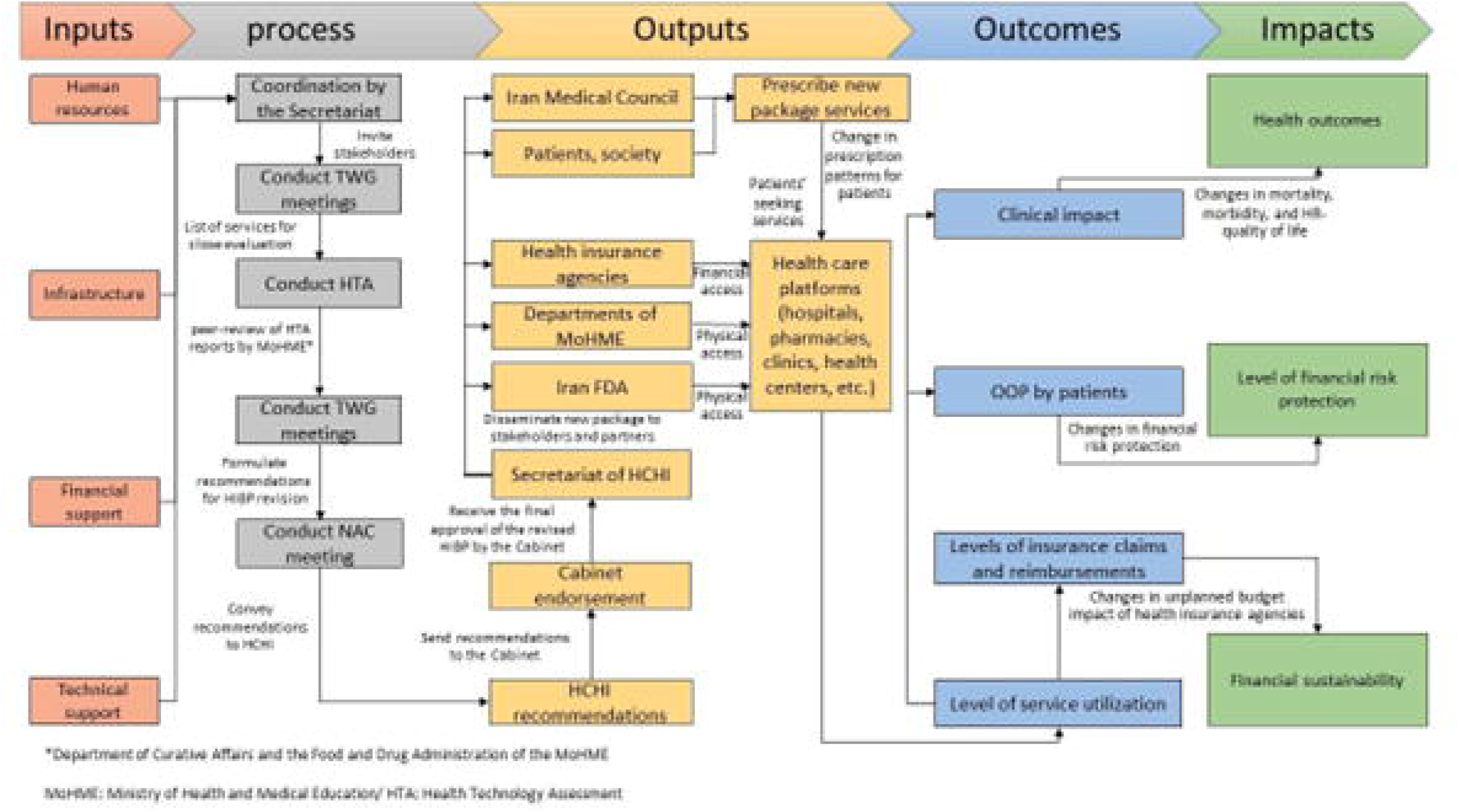
Logic model of HIBP revision in Iran

Inputs include human resources (e.g., policymakers and health providers), infrastructure, funding, and technical support—essential elements to enable evidence collection and deliberative decision-making. The revision process follows a structured sequence led by the MoHME’s HCHI Secretariat, beginning with the establishment of condition-specific TWGs and a national advisory committee (NAC). TWGs identify candidate interventions, assess evidence gaps, and commission necessary analyses (e.g., HTA, budget impact). Peer-reviewed findings are deliberated in a second TWG meeting, with final recommendations submitted to the NAC for endorsement. Outputs are formal approvals and instructions issued to key stakeholders, including insurance agencies, regulatory bodies, medical professionals, and the public. These actors are expected to adjust policies, financial coverage, service provision, and communication accordingly.

Outcomes include immediate effects such as changes in service use, insurance reimbursements, and out-of-pocket expenditures. These may influence prescribing practices and patient treatment behavior, with early signals of health outcomes observable in clinical indicators. Impacts refer to longer-term goals such as improved population health and enhanced financial protection. Revisions may also affect the sustainability of insurance schemes depending on the cost and uptake of newly included services.

### M&E indicators

From the initial long-list list of 57 indicators, divided over five themes, the TWG selected 36 for inclusion in the short-list. The relative weights of each theme, calculated from the average scores obtained from TWG members, are shown in Table 1.

**Table 1.** Indicators with their relative weights in the M&E framework for HIBP revision, by theme and type.

| Theme | Initial number of indicators on long-list | Number of indicators retained on short-list | Type | Weight |
|---|---|---|---|---|
| Stakeholder involvement | 7 | 4 | Process, output | 10% |
| Transparency | 13 | 7 | Process, output | 20% |
| Institutionalization | 20 | 13 | Process, output | 30% |
| Disease control | 8 | 5 | Outcome, impact | 16% |
| Financial implications | 9 | 7 | Outcome, impact | 24% |
| TOTAL | 57 | 36 |  | 100% |

Descriptions of each indicator and their metadata are provided in Supplementary file A.

### Results for the MS benefit package revision

This section summarizes the indicator scores for the MS benefit package revision, across the five themes. Full details are available in Supplementary file B. Stakeholder involvement scored high (94%), with full participation and follow-up in technical working groups (100%). However, the handling of appeals was rated lower due to limited uptake of participant suggestions. Transparency received an overall score of 78%. Most indicators—such as access to HTA reports and conflict-of-interest management—scored 100%, except for the non-publication of TWG meeting results. Institutionalization scored 80%, reflecting strong collaboration between institutions and widespread data sharing, though with some room for improvement. Disease control had a lower score (55%), with strong results on service availability and prescribing, but no measurable health outcomes yet due to the limited timeframe.

The financial performance score was 76%, reflecting notable financial effects on patients, insurers, and government, including shifts in local medicine production versus imports. Figure 3 shows changes in MS medication use after the March 2021 HIBP revision, with a decline in drugs subject to higher co-payment (Cinnovex, Avonex, Rebif, Betaferon) and increased use of newly covered medications (Ocrelizumab, Actovex).

**Figure 3.**
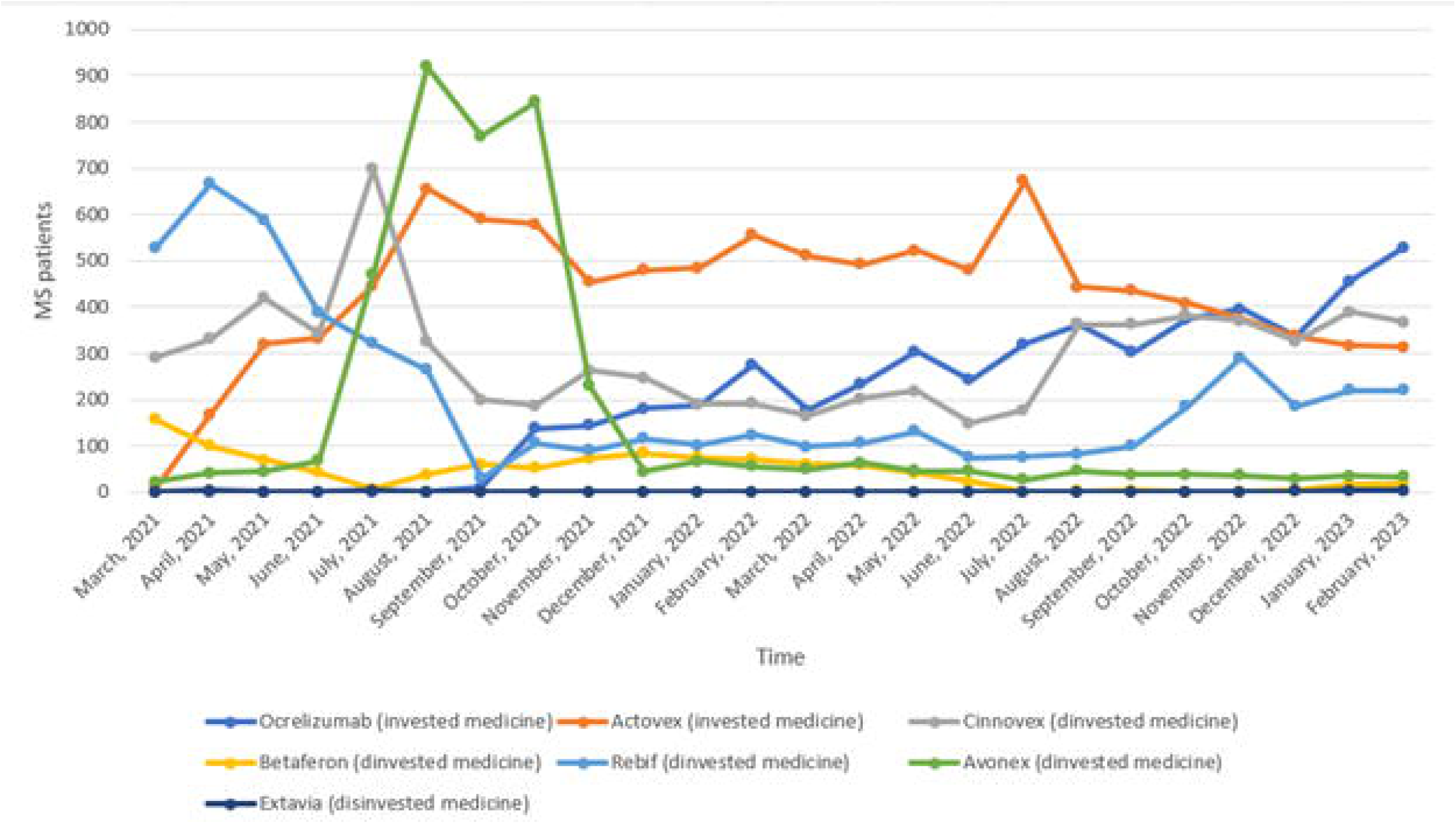
Patterns of utilization of invested and disinvested MS medicines after HIBP revision. (source: Iran Health insurance agency)

Figure 4 illustrates financial trends from March 2021 onwards, showing a drop in out-of-pocket expenses from over 20% to below 10%, while the share of costs covered by social health insurance rose from 75% to 94%.

**Figure 4.**
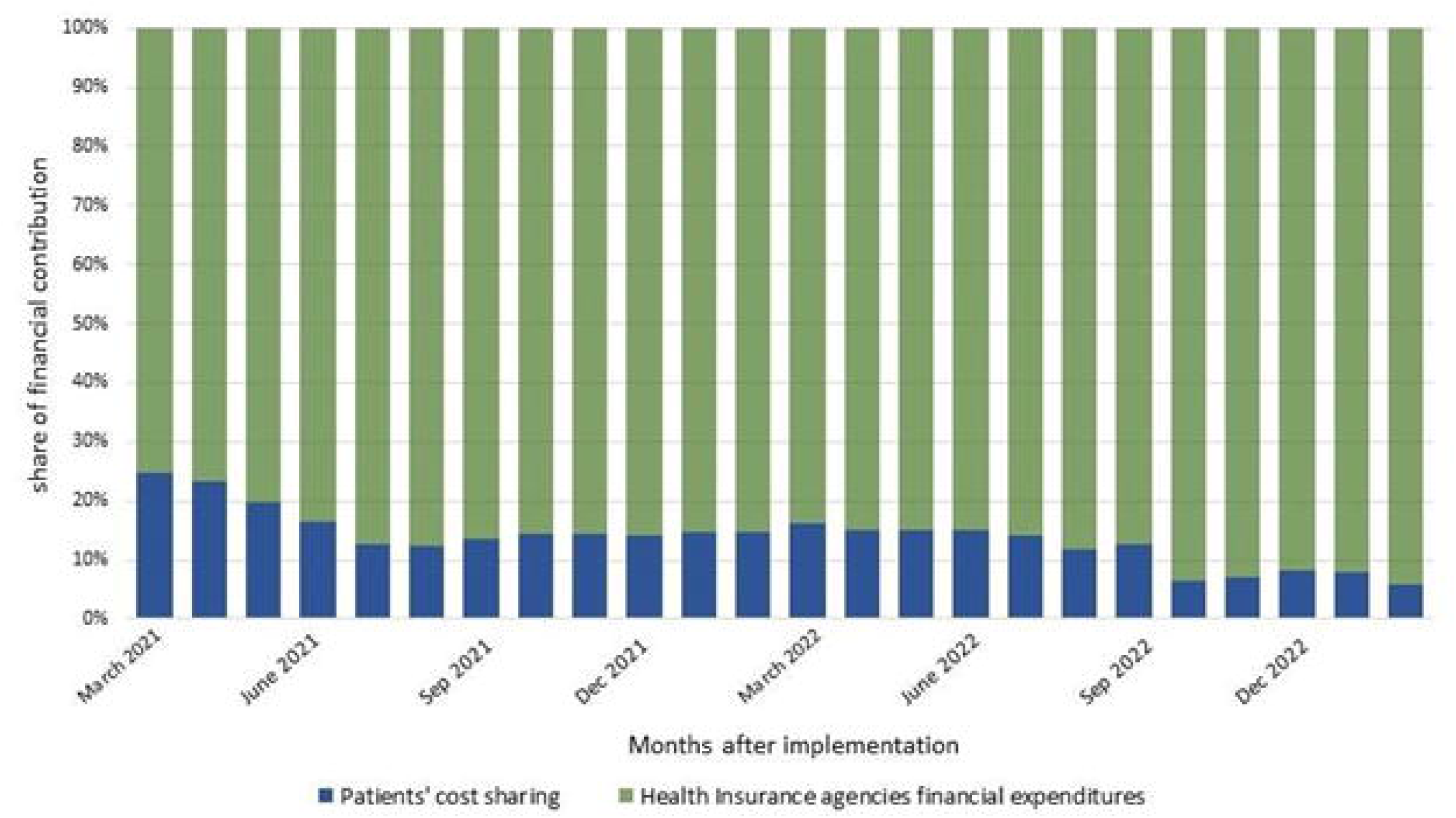
Financial share of health insurance and MS patients after HIBP revision.

The performance of MS benefit package revision on each of the five dimensions described above is depicted in a gauge meter (Figure 5). The overall performance on all five dimensions combined was calculated at 76%.

**Figure 5.**
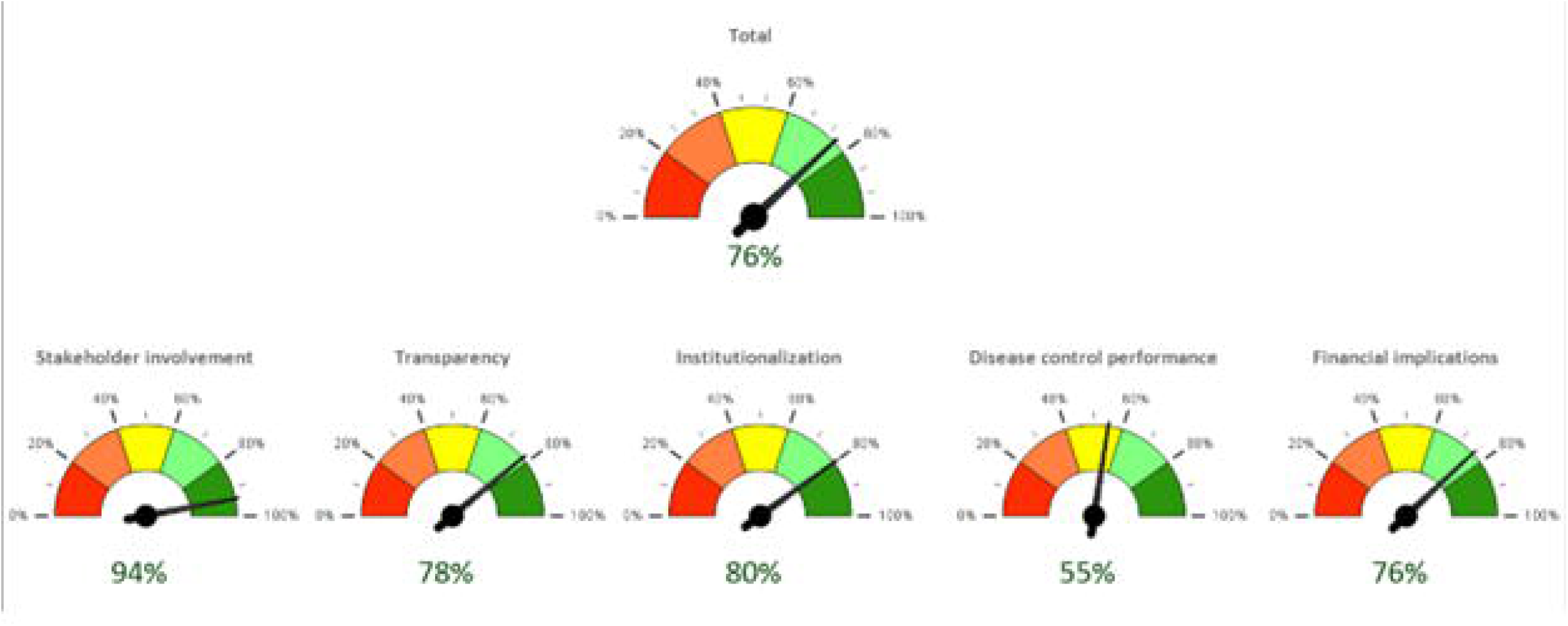
Performance of MS service package revision for the five dimensions of the M&E framework, and the calculated overall performance

## DISCUSSION

This study examined how a routine M&E framework for HIBP revision can be designed and implemented, and what insights this generates in practice. The findings indicate that it is feasible to develop such a framework, using a logic model to structure the revision process, a defined set of indicators to guide data collection, and consultation with stakeholders to ensure relevance and ownership. Its application to the MS benefit package shows that the framework can assess performance across key themes, including stakeholder involvement, transparency, institutionalization, disease control, and financial impact. While scores were generally high for most themes, weaker results were found for the appeal process and outcome measurement. These insights may guide future revisions and contribute to more systematic implementation of HIBP policies.

Our study is different in nature than existing evaluations of benefit package revision, which are largely one-off assessments, limiting their ability to track long-term implementation and impact. For example, the study by Gheorghe et al. in India evaluates the use of evidence in priority-setting decisions through a self-assessment tool that maps how systematically evidence is applied in healthcare decision-making.^13^ While this offers a useful analysis of evidence use, it does not provide a mechanism for ongoing monitoring. Similarly, Mbau et al. conducted two studies in Kenya, examining the institutionalization of health technology assessment (HTA) and the Health Benefits Package Advisory Panel (HBPAP) process using document reviews and stakeholder interviews.^14–15^ These studies help explain why certain aspects of the process succeed or fail but are not designed for routine monitoring.

In contrast with these studies, by using routine data for ongoing M&E, our approach enables continuous assessment and timely adjustments, rather than relying on retrospective or one-time evaluations. Moreover, our framework captures the entire logic model—from inputs and processes to outputs, outcomes, and impact—allowing for a more complete assessment of HBP revisions. This approach aligns with a recent call for improved frameworks on M&E of HBP revision^7^, and, to our knowledge, this is the first study to put this approach into practice.

Several challenges were encountered in designing and implementing the M&E framework. First, detecting changes in health outcomes such as morbidity or quality of life requires long-term data collection, raising issues of attribution as other factors may influence outcomes over time. For example, eight months after the MS package revision, a national currency reform increased medication prices, potentially affecting prescribing patterns and access to care. Second, the analysis of medicine use relied on insurance claim data, while data on diagnostic tests were not yet systematically collected. Strengthening electronic data systems will be essential, particularly for non-medicine services. Finally, as the MS package had been in place for less than three years, some indicators lacked sufficient data to inform performance scores.

## CONCLUSION

The development and application of the M&E framework has been useful in Iran: it provided practical insights into how the MS benefit package revision was implemented, where it worked well (such as stakeholder involvement and institutional collaboration), and where improvements are needed (such as appeals handling and data gaps for outcome measurement). It also supported a clearer division of responsibilities and encouraged better use of routine data.

More broadly, this study shows that it is possible to implement a routine M&E system for benefit package revision in a middle-income country. The framework offers a structured way to assess progress, identify problems, and support future decisions aimed at achieving universal health coverage.

## Data Availability

All data produced in the present study are available upon reasonable request to the authors.

## Acknowledgement

We thank Ahmed Esawi and Gavin Surgey for their review of earlier versions of this manuscript and inspiring discussions on implementation gaps in health benefit packages revisions.

## Research ethics approval

This project was approved by ethical committee at Tehran University of Medical Sciences (Approval ID: IR.TUMS.NIHR.REC.1399.021).

