## Supplementary file A for "Developing a Routine Monitoring and Evaluation Framework for Health Benefit Package Revision: Experience from Iran": supplementary file A.docx

### Supplementary file A. Metadata of 36 M&E indicators, divided into five categories

#### **I. Stakeholder involvement indicators for legitimacy**

| 101 | Indicator code |
| --- | --- |
| **Patient involvement in TWG meetings.** | Indicator |
| Legitimacy – Stakeholder involvement | Category |
| Process | Type |
| The presence of patients or their legal representatives in expert meetings is necessary to obtain opinions and make inclusive recommendations. | Definition |
| $\frac{number of meetings with patients' participation}{total number of meetings conducted} \times100$ | Method of analysis |
| At least 50% | Aspiration |
| Number of meetings conducted  Formal invitation letter for the meetings | Required data |
| The HCHI Secretariat collects relevant documents from its archives. | Method and focal point for data collection |
| Yearly | Frequency of data collection |
| 25% | Weight |

| 102 | Indicator code |
| --- | --- |
| **Other stakeholders’ participation in TWG meetings.** | Indicator |
| Legitimacy – Stakeholder involvement | Category |
| Activity | Type |
| For each requested service TWGs are held and the Secretariat officially invites relevant stakeholders. This indicator is calculated for all stakeholders (SSO, IHIO, AHSO insurance agencies, Deputy of Treatment, Iran FDA) | Definition |
| $\frac{number of attendances by stakeholders}{total number of meetings} \times100$ | Method of analysis |
| 100% | Aspiration |
| Number of conducted TWGs  Number of attendance of every stakeholder in TWG meetings  Official invitation letters of the Secretariat to invite stakeholders | Required data |
| The Secretariat retrieves the documents by referring to its archives. | Method and focal point for data collection |
| Yearly | Frequency of data collection |
| 24% | Weight |

| 103 | Indicator code |
| --- | --- |
| **Follow-up of recommendations after benefit package reviews.** | Indicator |
| Legitimacy – Stakeholder involvement | Category |
| Output | Type |
| TWG and NAC review and formulate recommendations for each eligible service | Definition |
| $\frac{number of services reviewed in NAC meetings}{total number of services reviewed in TWG meetings} \times100$ | Method of analysis |
| 100% | Aspiration |
| Number of services reviewed in TWGs meetings  Number of services reviewed in NAC meetings | Required data |
| The Secretariat retrieves relevant documents from its archives. | Method and focal point for data collection |
| Yearly | Frequency of data collection |
| 25% | Weight |

| 104 | Indicator code |
| --- | --- |
| **HCHI’s handling of appeals against (proposed) benefit package revisions.** | Indicator |
| Legitimacy – Stakeholder involvement | Category |
| Output | Type |
| Each of the beneficiaries can register an appeal against decisions or recommendations by TWGs, NACs, and HCHI; meetings request a review for the approvals of the management meetings and the Supreme Council of Health Insurance of the country. | Definition |
| $\frac{number of appeals handled}{total number of appeals received by the secretariat} \times100$ | Method of analysis |
| 100% | Aspiration |
| Appeals against TWG recommendations  Appeals against NAC recommendations  Appeals against HCHI recommendations  Replies to any of the above appeals | Required data |
| The HCHI Secretariat retrieves the relevant documents from its archives. | Method and focal point for data collection |
| Yearly | Frequency of data collection |
| 26% | Weight |

#### **II. Transparency indicators for legitimacy**

| 201 | Indicator code |
| --- | --- |
| **Rationale provided for HIBP review of a particular condition.** | Indicator |
| Legitimacy – Transparency | Category |
| Process | Type |
| Providing explanations regarding the instructions of the review meetings of the basic insurance package interventions helps to better understand the issue and more active participation of the stakeholders. This is important to create a common understanding between the stakeholders. The reasons can include compliance with the country's disease burden, financial protection of the patient, solving an important challenge, completing the case, etc. | Definition |
| Survey to obtain stakeholders’ opinions on the choice and rationale for choosing a particular condition and associated services/interventions for HIBP review.  Survey, using 5-point Likert scale. Very good: provide at least two relevant reasons regarding the importance of the topic – Good – Medium: giving reasons for the importance of the subject – Weak – Very poor | Method of analysis |
| Expected: at least the medium | Aspiration |
| Stakeholder opinion | Required data |
| Conducting a survey among stakeholders (interviews, questionnaires or expert meeting) by the Secretariat | Method and focal point for data collection |
| For each service/disease analyzed | Frequency of data collection |
| 14% | Weight |

| 202 | Indicator code |
| --- | --- |
| **Use of peer-reviewed HTA reports.** | Indicator |
| Legitimacy – Transparency | Category |
| Output | Type |
| The existence of guidelines for the preparation of health technology assessment helps to make the policy making process more data-driven. | Definition |
| $\frac{number of peer reviewed well designed HTA reports used}{number of HTA reports used in meetings} \times100$ | Method of analysis |
| Expected: 100% | Aspiration |
| Guidelines for the preparation and review of HTA reports  Number of HTA studies used in the meetings  Number of peer-reviewed HTA reports | Required data |
| The Secretariat collects relevant documents by referring to its archive. | Method and focal point for data collection |
| Yearly | Frequency of data collection |
| 14% | Weight |

| 203 | Indicator code |
| --- | --- |
| **Use of predefined criteria to review interventions in TWG meetings.** | Indicator |
| Legitimacy – Transparency | Category |
| Output | Type |
| This indicator refers to the use of predefined criteria during the deliberation process to formulate recommendations. | Definition |
| $\frac{number of services that used predefined criteria for analysis}{total number of services analyzed} \times100$ | Method of analysis |
| 100% | Aspiration |
| Number of services analyzed.  Filled checklists of the predefined criteria for each service analyzed. | Required data |
| The Secretariat collects relevant documents by referring to its archive. | Method and focal point for data collection |
| Yearly | Frequency of data collection |
| 16% | Weight |

| 204 | Indicator code |
| --- | --- |
| **Stakeholders’ access to evidence.** | Indicator |
| Legitimacy – Transparency | Category |
| Process | Type |
| This indicator seeks to measure stakeholders' access to documents and evidence that is used in the decision-making process. | Definition |
| Survey, using the Likert scale:  Very good: access to all evidence one week before the meeting – Good – Medium: access to all evidence three days before the meeting – Weak – Very weak: lack of access to evidence before the meeting | Method of analysis |
| Expected: medium level | Aspiration |
| Documents indicating the availability of evidence such as including sending an email, through formal letter attachment. | Required data |
| The Secretariat collects documents related to this indicator by referring to the archive. | Method and focal point for data collection |
| Per service | Frequency of data collection |
| 14% | Weight |

| 205 | Indicator code |
| --- | --- |
| **Publication of TWG meeting results.** | Indicator |
| Legitimacy – Transparency | Category |
| Output | Type |
| In order to inform the public society, the results of TWGs, NAC and HCHI meetings are published. | Definition |
| $\frac{number of published results of TWGs, NACs and HCHI meetings}{total number of TWGs, NACs and HCHI meetings} \times100$ | Method of analysis |
| 100% | Aspiration |
| Number of TWGs, NACs, and HCHI meetings conducted  Number of published TWGs, NAC, and HCHI meetings | Required data |
| The Secretariat collects documents related to this indicator by referring to the archive. | Method and focal point for data collection |
| Yearly | Frequency of data collection |
| 14% | Weight |

| 206 | Indicator code |
| --- | --- |
| **Acceptability of time interval between request and actual receipt of HTA reports.** | Indicator |
| Legitimacy – Transparency | Category |
| Process | Type |
| The time interval between requesting health technology assessment by the Secretariat and receiving peer-reviewed report | Definition |
| Calculation of the time interval in units of months from the time of sending the request to the time of delivery of the report | Method of analysis |
| One month for only the review the HTA  Six months for conducting a full HTA | Aspiration |
| The time of requests sent by the Secretariat to the Deputy of Treatment or Iran FDA  The time of delivery of the report from the Deputy of Treatment or Iran FDA | Required data |
| The Secretariat collects documents related to this indicator by referring to the archive. | Method and focal point for data collection |
| Yearly | Frequency of data collection |
| 14% | Weight |

| 207 | Indicator code |
| --- | --- |
| **Declaration of conflict of interest by stakeholders.** | Indicator |
| Legitimacy - Transparency | Category |
| Output | Type |
| To ensure impartiality of the participants, all of them are asked to enclose their potential conflicts of interest about the agenda of the meetings | Definition |
| $\frac{number of filled conflict of interest forms}{total number of participants involved in the decision making processes} \times100$ | Method of analysis |
| 100% | Aspiration |
| Number of people involved in the meetings  Number of filled conflict of interest forms | Required data |
| The Secretariat retrieves the documents by referring to its archives. | Method and focal point for data collection |
| Every six months | Frequency of data collection |
| 14% | Weight |

#### **III. Institutionalization indicators**

| 301 | Indicator code |
| --- | --- |
| **NAC appraisal of TWG recommendations.** | Indicator |
| Institutionalization | Category |
| Output | Type |
| The HCHI Secretariat forwards TWG recommendations to the NAC for their appraisal and endorsement | Definition |
| $\frac{number of approvals of the TWGs discussed in NAC}{total number of approvals of the TWGs} \times100$ | Method of analysis |
| 100% | Aspiration |
| Number of TWGs’ approvals  Number of TWGs’ approvals discussed in NACs | Required data |
| The Secretariat retrieves the documents by referring to its archives. | Method and focal point for data collection |
| Yearly | Frequency of data collection |
| 7% | Weight |

| 302 | Indicator code |
| --- | --- |
| **HCHI Secretariat follow-up of NAC recommendations.** | Indicator |
| Institutionalization | Category |
| Output | Type |
| The Secretariat forwards the approvals by NACs to HCHI. | Definition |
| $\frac{number of approvals of the NACs discussed in HCHI}{total number of approvals of the NACs} \times100$ | Method of analysis |
| 100% | Aspiration |
| Number of NACs’ approvals  Number of NACs’ approvals discussed in HCHI | Required data |
| The Secretariat retrieves the documents by referring to its archives. | Method and focal point for data collection |
| Yearly | Frequency of data collection |
| 7% | Weight |

| 303 | Indicator code |
| --- | --- |
| **PBO decisions after studying the NAC recommendations.** | Indicator |
| Institutionalization | Category |
| Output | Type |
| The Secretariat forwards the changes of HIBP to Program & Budgeting Organization | Definition |
| $\frac{number of changes in HIBP sent to program \& budgeting organization}{total number of the change in HIBP} \times100$ | Method of analysis |
| 100% | Aspiration |
| Number of changes in HIBP  Number of changes in HIBP sent to PBO  Formal letters issued by the Secretariat to PBO | Required data |
| The Secretariat retrieves the documents by referring to its archives. | Method and focal point for data collection |
| Monthly | Frequency of data collection |
| 7% | Weight |

| 304 | Indicator code |
| --- | --- |
| **Cabinet decision on HIBP revisions.** | Indicator |
| Institutionalization | Category |
| Output | Type |
| The Program & Budgeting Organization takes the changes of HIBP to the Cabinet. | Definition |
| $\frac{number of changes in HIBP sent to the Cabinet}{total number of changes in HIBP received by program \& budgeting organization} \times100$ | Method of analysis |
| 100% | Aspiration |
| Number of changes in HIBP are received to PBO  Number of changes in HIBP sent to the Cabinet  Formal letters issued by the PBO to the Cabinet | Required data |
| The Secretariat asks the PBO to send evidence (e.g formal letter) on sending the HIBP change to the Cabinet. | Method and focal point for data collection |
| Monthly | Frequency of data collection |
| 7% | Weight |

| 305 | Indicator code |
| --- | --- |
| **Government instructions to stakeholders about HIBP revisions.** | Indicator |
| Institutionalization | Category |
| Output | Type |
| The Secretariat proposes the changes of HIBP to the stakeholders. | Definition |
| $\frac{number of changes in HIBP sent to stakeholders}{total number of changes in HIBP approved by HCHI and Cabinet (if applicable)} \times100$ | Method of analysis |
| 100% | Aspiration |
| Number of changes of HIBP approved by HCHI and the Cabinet (if applicable)  Formal letters issued by the Secretariat to the stakeholders | Required data |
| The Secretariat retrieves the documents by referring to its archives. | Method and focal point for data collection |
| Monthly | Frequency of data collection |
| 8% | Weight |

| 306 | indicator |
| --- | --- |
| **Implementation of HIBP revisions by the Health Deputy of MoHME.** | Indicator |
| Institutionalization | Category |
| Output | Type |
| The Health Deputy informs health centers of the HIBP revision | Definition |
| $\frac{number of changes in HIBP sent to health centers (PHC structure)}{total number of changes in HIBP received by the Health Deputy of MoHME} \times100$ | Method of analysis |
| 100% | Aspiration |
| Number of changes in HIBP related to PHC sent to the Health Deputy.  Formal letters issued by the Health Deputy to the health centers | Required data |
| The Secretariat asks the Health Deputy to retrieve the documents by referring to its archives. | Method and focal point for data collection |
| Monthly | Frequency of data collection |
| 5% | Weight |

| 307 | Indicator code |
| --- | --- |
| **Implementation of HIBP revisions by the Deputy of Treatment of the MoHME.** | Indicator |
| Institutionalization | Category |
| Output | Type |
| The Deputy of Treatment informs all medical centers under supervision of medical universities across the country of the HIBP revision | Definition |
| $\frac{number of changes in HIBP sent to medical centers}{total number of changes in HIBP received by the treatment deputy of MoHME} \times100$ | Method of analysis |
| 100% | Aspiration |
| Number of changes in HIBP related to medical centers and sent to the Deputy of Treatment  Formal letters issued by the Deputy of Treatment to medical universities | Required data |
| The Deputy of Treatment informs medical universities of the HIBP revision. | Method and focal point for data collection |
| Monthly | Frequency of data collection |
| 5% | Weight |

| 308 | Indicator code |
| --- | --- |
| **Implementation of HIBP revision by health insurance agencies.** | Indicator |
| Institutionalization | Category |
| Output | Type |
| Health insurance agencies inform their subordinate units across all provinces of the HIBP revision | Definition |
| $\frac{number of changes in HIBP sent to subordinate units}{total number of changes in HIBP received by SSO} \times100$  $\frac{number of changes in HIBP sent to subordinate units}{total number of changes in HIBP received by IHIO} \times100$  $\frac{number of changes of HIBP sent to subordinate units}{number of changes in HIBP received by AHSO} \times100$ | Method of analysis |
| 100% | Aspiration |
| Number of changes of HIBP sent to SSO  Number of changes of HIBP sent to IHIO  Number of changes of HIBP sent to AHSO  Formal letters issued by SSO to the subordinate units in provinces  Formal letters issued by IHIO to the subordinate units in provinces  Formal letters issued by AHSO to the subordinate units in provinces | Required data |
| The insurance organizations provide the basic documentation of sending the Secretariat's notifications to the subordinate units to the Secretariat  The Secretariat collects the documents for notification of approvals related to health insurance agencies. | Method and focal point for data collection |
| Monthly | Frequency of data collection |
| 15% | Weight |

| 309 | Indicator code |
| --- | --- |
| **Implementation of the revised HIBP by Iran FDA.** | Indicator |
| Institutionalization | Category |
| Output | Type |
| Iran FDA takes the HIBP revision to its partners (e.g. pharmaceutical companies, drugstores) | Definition |
| $\frac{number of changes in HIBP sent to partners}{total number of changes in HIBP received by Iran FDA} \times100$ | Method of analysis |
| 100% | Aspiration |
| Number of changes in HIBP related to pharmaceutical productions sent to Iran FDA  Formal letters issued by Iran FDA to its partners | Required data |
| Iran FDA brings the documents of the Secretariat's notifications to its partners.  The Secretariat collects the documents for the notification of the approvals related to the Deputy of Treatment. | Method and focal point for data collection |
| Monthly | Frequency of data collection |
| 5% | Weight |

| 310 | Indicator code |
| --- | --- |
| **Periodic reporting of M&E data to HCHI Secretariat by the Health Deputy of MoHME.** | Indicator |
| Institutionalization | Category |
| Output | Type |
| The Health Deputy provides the Secretariat with the data required for monitoring and evaluation of HIBP revision | Definition |
| $\frac{number of sending required data to the secretariat by health deputy of MoHME}{total number of requested data sent to health deputy of MoHME by the secretariat} \times100$ | Method of analysis |
| 100% | Aspiration |
| Formal application for data availability by the Secretariat to the Health Deputy Documentation of the letter related to the response to the requests received by the Health Deputy | Required data |
| The Secretariat collects relevant documents by referring to its archive. | Method and focal point for data collection |
| Yearly | Frequency of data collection |
| 5% | Weight |

| 311 | Indicator code |
| --- | --- |
| **Periodic reporting of M&E data to HCHI Secretariat by the Deputy of Treatment of MoHME.** | Indicator |
| Institutionalization | Category |
| Output | Type |
| The Deputy of Treatment provides the Secretariat with data required for monitoring and evaluation of HIBP revision | Definition |
| $\frac{number of sending required data to the secretariat by the treatment deputy of MoHME}{total number of requested data sent to the treatment deputy of MoHME by the secretariat} \times100$ | Method of analysis |
| 100% | Aspiration |
| Formal application for data availability by the Secretariat to the Deputy of Treatment  Documentation of the letter related to the response to the requests received by the Deputy of Treatment | Required data |
| The Secretariat collects relevant documents by referring to its archive. | Method and focal point for data collection |
| Yearly | Frequency of data collection |
| 7% | Weight |

| 312 | Indicator code |
| --- | --- |
| **Periodic reporting of M&E data to HCHI Secretariat by health insurance agencies.** | Indicator |
| Institutionalization | Category |
| Output | Type |
| Health insurance agencies provide the Secretariat with the data required for monitoring and evaluation of HIBP revision. | Definition |
| $\frac{number of sending required data to the secretariat by SSO}{total number of requested data sent to SSO by the secretariat} \times100$  $\frac{number of sending required data to the secretariat by IHIO}{total number of requested data sent to IHIO by the secretariat} \times100$  $\frac{number of sending required data to the secretariat by AHSO}{total number of requested data sent to AHSO by the secretariat} \times100$ | Method of analysis |
| 100% | Aspiration |
| Formal application for data availability by the Secretariat to SSO by the Secretariat  Documentation of the letter related to the response to the requests received by SSO  Formal application for data availability by the Secretariat to IHIO by the Secretariat  Documentation of the letter related to the response to the requests received by IHIO  Formal application for data availability by the Secretariat to AHSO by the Secretariat  Documentation of the letter related to the response to the requests received by AHSO | Required data |
| The Secretariat collects relevant documents by referring to its archive. | Method and focal point for data collection |
| Yearly | Frequency of data collection |
| 15% | Weight |

| 313 | Indicator code |
| --- | --- |
| **Periodic reporting of M&E data to HCHI Secretariat by Iran FDA.** | Indicator |
| Institutionalization | Category |
| Output | Type |
| Iran FDA provides the Secretariat with data required for monitoring and evaluation of HIBP revision | Definition |
| $\frac{number of sending required data to the secretariat by Iran FDA}{total number of requested data sent to Iran FDA by the secretariat} \times100$ | Method of analysis |
| 100% | Aspiration |
| Formal application for data availability by the Secretariat to Iran FDA by the Secretariat  Documentation of the letter related to the response to the requests received by Iran FDA | Required data |
| The Secretariat collects relevant documents by referring to its archive. | Method and focal point for data collection |
| Yearly | Frequency of data collection |
| 7% | Weight |

#### **IV. Disease control performance indicators**

| 401 | Indicator code |
| --- | --- |
| **Change in service availability at hospitals, pharmacies and diagnostic & treatment centers after Government instruction to implement HIBP revision.** | Indicator |
| Disease control performance | Category |
| Outcome | Type |
| This indicator measure changes in access to services caused by changes of HIBP | Definition |
| Before/after | Method of analysis |
| The expected changes are determined on a case by case basis. | Aspiration |
| Availability of the services provision before HIBP revision  Availability of the services provision after HIBP revision | Required data |
| Iran FDA provides pharmaceutical data referring to the TTAC system.  Deputy of Treatment provides data related to inpatient services using the SEPAS database.  Health insurance agencies provide data related to outpatients’ services. | Method and focal point for data collection |
| Per service | Frequency of data collection |
| 30% | Weight |

| 402 | Indicator code |
| --- | --- |
| **Change in doctors’ prescriptions pattern after HIBP revision.** | Indicator |
| Disease control performance | Category |
| Outcome | Type |
| Change in the prescription pattern of doctors is one of the performance indicators. | Definition |
| Before/after analysis | Method of analysis |
| The expected changes are determined case by case. | Aspiration |
| Time series prescription pattern before HIBP revision  Time series prescription pattern after HIBP revision | Required data |
| Health insurance agencies and the Deputy of Treatment collect data by referring to their archives and send it to the Secretariat (electronically as much as possible). | Method and focal point for data collection |
| Per service | Frequency of data collection |
| 25% | Weight |

| 403 | Indicator code |
| --- | --- |
| **Change in quality of life of patients with index condition after Government instruction to implement HIBP revision.** | Indicator |
| Disease control performance | Category |
| Impact | Type |
| This indicator measures the changes in the quality of life of patients, caused by changes of HIBP. | Definition |
| Conduct patient surveys and register them in a database to follow.  Conduct statistical modelling if required infrastructure is not well designed. | Method of analysis |
| The expected changes are determined case by case. | Aspiration |
| Change in quality of life of the target patients before implementation of HIBP revision | Required data |
| Survey by the Secretariat in cooperation with patient support associations. | Method and focal point for data collection |
| Per service | Frequency of data collection |
| 15% | Weight |

| 404 | Indicator code |
| --- | --- |
| **Change in morbidity of patients with index condition after Government instruction to implement HIBP revision.** | Indicator |
| Disease control performance | Category |
| Impact | Type |
| This indicator measures the changes in the morbidity of patients, caused by changes of HIBP. | Definition |
| Conduct patient surveys and register them in a database to follow.  Conduct statistical modelling if required infrastructure is not well designed. | Method of analysis |
| The expected changes are determined case by case. | Aspiration |
| Change in morbidity among target patients before implementation of HIBP revision | Required data |
| Survey by the Secretariat in cooperation with patient support associations. | Method and focal point for data collection |
| Per service | Frequency of data collection |
| 15% | Weight |

| 405 | Indicator code |
| --- | --- |
| **Change in mortality of patients with index condition after Government instruction to implement HIBP revision**. | Indicator |
| Disease control performance | Category |
| Impact | Type |
| This indicator measures the changes in the mortality of patients, caused by changes of HIBP. | Definition |
| Conduct patient surveys and register them in a database to follow.  Conduct statistical modelling if required infrastructure is not well designed. | Method of analysis |
| The expected changes are determined case by case. | Aspiration |
| Change in mortality among the target patients before implementation of HIBP revision | Required data |
| Survey by the Secretariat in cooperation with patient support associations. | Method and focal point for data collection |
| Per service | Frequency of data collection |
| 15% | Weight |

#### **V. Financial performance indicators**

| 501 | Indicator code |
| --- | --- |
| **Change in patients’ out-of-pocket expenditure (OOP) after HIBP revision.** | Indicator |
| Financial implications | Category |
| Outcome | Type |
| This indicator measures changes in patients' out-of-pocket payments following HIBP revision | Definition |
| Before/after | Method of analysis |
| The expected changes are determined case by case. | Aspiration |
| OOP before HIBP revision  OOP after HIBP revision | Required data |
| Iran FDA provides data of OOP related to pharmaceuticals utilization referring to TTAC system.  Deputy of Treatment provides data of OOP using the SEPAS database.  Health insurance agencies provide data of OOP using their databases. | Method and focal point for data collection |
| Per service | Frequency of data collection |
| 10% | Weight |

| 502 | Indicator code |
| --- | --- |
| **Change in MoHME expenditure after HIBP revision.** | Indicator |
| Financial implications | Category |
| Outcome | Type |
| The implementation of changes in the basic insurance package can affect the financial resources of MoHME. | Definition |
| Before/after | Method of analysis |
| The expected changes are determined case by case. | Aspiration |
| MoHME expenditure before HIBP revision  MoHME expenditure after HIBP revision | Required data |
| Deputy of Treatment provides data of changes in expenditure using the databases. | Method and focal point for data collection |
| Per service | Frequency of data collection |
| 10% | Weight |

| 503 | Indicator code |
| --- | --- |
| **Change in health insurance agencies’ expenditure after HIBP revision.** | Indicator |
| Financial implications | Category |
| Outcome | Type |
| The implementation of HIBP revision affects the financial resources of health insurance agencies. | Definition |
| Before/after | Method of analysis |
| The expected changes are determined case by case. | Aspiration |
| Health insurance agencies’ budget and expenditure before HIBP revision  Health insurance agencies’ budget and expenditure after HIBP revision | Required data |
| Health insurance agencies provide data of budget and expenditure changes using the databases. | Method and focal point for data collection |
| Per service | Frequency of data collection |
| 10% | Weight |

| 504 | Indicator code |
| --- | --- |
| **Time interval (in months) between financial claims by service providers and actual reimbursement by health insurance agencies.** | Indicator |
| Financial implications | Category |
| Outcome | Type |
| This indicator measures the change in the interval time between service provision and financial settlement of health insurance agencies after HIBP revision | Definition |
| Before/after | Method of analysis |
| The expected changes are determined case by case | Aspiration |
| Service delivery time  Financial settlement time | Required data |
| The Deputy of Treatment collects information of the time of service delivery using SEPAS.  The Deputy of Treatment collects information of the time of the pay by health insurance agencies | Method and focal point for data collection |
| Per service | Frequency of data collection |
| 15% | Weight |

| 505 | Indicator code |
| --- | --- |
| **Change in financial sustainability of health insurance agencies after HIBP revision.** | Indicator |
| Financial implications | Category |
| Impact | Type |
| This indicator aims to measure changes in the financial sustainability of health insurance agencies after HIBP revision  Financial instability means imposing an unplanned financial burden. | Definition |
| Before/after | Method of analysis |
| The expected changes are determined case by case. | Aspiration |
| The unplanned financial burden before the implementation of HIBP revision  The unplanned financial burden after the implementation of HIBP revision | Required data |
| Health insurance agencies provide information regarding the change in their financial sustainability. | Method and focal point for data collection |
| Per service | Frequency of data collection |
| 15% | Weight |

| 506 | Indicator code |
| --- | --- |
| **Change in financial risk protection (FRP) after HIBP revision.** | Indicator |
| Financial implications | Category |
| Impact | Type |
| This indicator aims to measure changes in financial risk protection of patients following HIBP revision. Financial risk protection of patients means preventing occurring catastrophic costs for patients. The average monthly out-of-pocket threshold for patients is 12.5 US dollars. | Definition |
| Before/after | Method of analysis |
| The expected changes are determined case by case. | Aspiration |
| FRP before the implementation of HIBP revision  FRP after the implementation of HIBP revision | Required data |
| Iran FDA provides data of OOP related to pharmaceuticals utilization referring to TTAC system.  Deputy of Treatment provides data of OOP using the SEPAS database.  Health insurance agencies provide data of OOP using their databases. | Method and focal point for data collection |
| Per service | Frequency of data collection |
| 10% | Weight |

| 507 | Indicator code |
| --- | --- |
| **Changes in local production and importation of pharmaceuticals after HIBP revision.** | Indicator |
| Financial implications | Category |
| Outcome | Type |
| Changes in the production or import of pharmaceuticals following HIBP revision. | Definition |
| Before/after | Method of analysis |
| The expected changes are determined case by case. | Aspiration |
| Changes in import/production targeted pharmaceuticals before HIBP revision.  Changes in import/production targeted pharmaceuticals after HIBP revision. | Required data |
| Iran FDA provides data referring to the TTAC system. | Method and focal point for data collection |
| Per service | Frequency of data collection |
| 5% | Weight |
