## Supplementary file B for "Developing a Routine Monitoring and Evaluation Framework for Health Benefit Package Revision: Experience from Iran": supplementary file B.docx

### Supplementary file B: Evaluation of the Multiple Sclerosis service package revision based on selected M&E indicators (divided into five categories)

#### I. Stakeholder involvement

**Indicator 101: Patient involvement in TWG meetings**

Two TWG meetings for MS service package revision were held. Patient representatives participated in both of them.

Indicator=2/2*100=100%

**Indicator 102: Other stakeholders’ participation in TWG meetings**

Participation rates of the various stakeholders were as follows:

Social security organization	Indicator=2/2*100=100%

Health Insurance Organization	Indicator=2/2*100=100%

Armed Forces Treatment Services Organization	Indicator=2/2*100=100%

Imam Khomeini Relief Committee	Indicator=2/2*100=100%

Deputy of Treatment	Indicator=2/2*100=100%

Health Deputy: not invited to any of the two meetings	Indicator=0/2*100=0%

Medical Council: participated in one meeting only	Indicator=1/2*100=50%

Program & Budgeting Organization: invited but did not participate	Indicator=0/2*100=0%

**Indicator 103: Follow-up of recommendations after benefit package reviews**

Nine services in the MS service package were reviewed by the TWG; the results of all nine reviews were presented to the NAC for their validation.

Indicator=9/9*100=100%

**Indicator 104: HCHI’s handling of appeals against (proposed) benefit package revisions**

HCHI received two requests:

1. HCHI received a request to change the coverage of Ocrelizumab.

2. The Deputy of Treatment services requested HCHI to change the level of cost sharing by patients from 30% to 10%.

Both requests were handled by HCHI.

Indicator=2/2*100=100%

#### II. Transparency indicators

**Indicator 201: Rationale provided for HIBP review of a particular condition**

With the conducted survey, it was found that the stakeholders that participated in the meeting fully agreed with the need for and justification of HIBP review for multiple sclerosis. Therefore, the acceptability was 100%.

**Indicator 202: Use of peer-reviewed HTA reports**

HTA reports were produced and consulted for two expensive new medicines: Ocrelizumab and Alemtuzumab.

Both reports were technically referred to by the Deputy Minister of Medicine and the Iran FDA.

Indicator=2/2*100=100%

**Indicator 203: Use of predefined criteria to review interventions in TWG meetings**

Nine MS interventions were nominated for review. Predetermined inclusion/exclusion criteria were used for all nine of them.

Indicator=9/9*100=100%

**Indicator 204: Stakeholders’ access to evidence**

Stakeholders expressed their full satisfaction with the documents and the evidence made available to them prior to the TWG meetings. The performance rate was 100%.

**Indicator 205: Publication of TWG meeting results**

Resolutions from the TWG meetings were made publicly available, but the MS HIBP revisions were not.

Indicator=0/1*100=0%

Decisions taken by the NAC were made publicly available, but the MS HIBP service revisions were not.

Indicator=0/1*100=0%

Resolutions of the HCHI meeting were made publicly available. They were actually published on the HCHI website.

Indicator=1/1*100=100%

**Indicator 206: Acceptability of time interval between request and actual receipt of HTA reports**

The time interval was three months, which is shorter than the six-months aspiration level. Therefore, the performance on this indicator was 100%.

**Indicator 207: Declaration of conflict of interest by stakeholders**

Two expert meetings were held. Conflict-of-interest forms were completed by participants in only one of these meetings. Expert meetings were held online.

Indicator=0/31*100=0%

#### III. Institutionalization indicators

**Indicator 301: NAC appraisal of TWG recommendations**

Two TWGs were held, one of which resulted in a set of recommendations. These were submitted to the NAC for their appraisal and endorsement.

Indicator=1/1*100=100%

**Indicator 302: HCHI Secretariat follow-up of NAC recommendations**

A NAC meeting was held. The resolution that came out of that meeting was taken up by the HCHI Secretariat.

Indicator=1/1*100=100%

**Indicator 303: PBO decisions after studying the NAC recommendations**

The NAC recommended a 90% insurance coverage for Ocrelizumab and Alemtuzumab prescribed in outpatient departments; this made it necessary to obtain approval from the Cabinet. The HCHI requested the PBO to endorse this decision.

Indicator=1/1*100=100%

**Indicator 304: Cabinet decision on HIBP revisions**

The PBO approval was forwarded to the Cabinet for final approval; once obtained from the ministerial committee the approval was announced.

Indicator=1/1*100=100%

**Indicator 305: Government instructions to stakeholders about HIBP revisions**

HCHI issued the new MS HIBP and issued letters to request health insurance agencies and relevant stakeholders to implement the revision.

Indicator=1/1*100=100%

**Indicator 306: Government instructions to stakeholders about HIBP revision**

Since there was no service related to the health department in the new package for patients with MS, the notification was not sent to the health deputy.

Indicator=0/1*100=0%

**Indicator 307: Implementation of HIBP revision by the Deputy of Treatment**

The Deputy of Treatment instructed medical universities across the country to establish provincial committees to cross-check prescriptions for a limited list of high-cost medicines, among which Ocrelizumab, as well as a special national committee for the approval of Alemtuzumab.

The formation of the special Alemtuzumab committee, which would review treatment guidelines in order to promote rational use and reduce side-effects, failed due to non-cooperation of the manufacturer.

Indicator=1/2*100=50%

**Indicator 308: Implementation of HIBP revision by health insurance agencies**

It was decided that the health insurance agencies should implement all nine changes in the package of medical services; all three organizations implemented eight changes.

The Social Security Organization implemented changes for eight out of nine interventions.

Indicator=8/9*100=89%

The health insurance organization implemented changes for eight out of nine interventions.

Indicator=8/9*100=89%

The Armed Forces Treatment Services Organization implemented eight changes out of nine interventions.

Indicator=8/9*100=89%

**Indicator 309: Implementation of the revised HIBP by Iran FDA**

It was decided that a change in the supply systems of the new drugs Ocrelizumab and Alemtuzumab should be made, which was done for Ocrelizumab first, then due to the weak coordination with the producing company, the approval was not fully implemented.

The procurement from abroad of alemtuzumab was not coordinated with the supplier (importer) company.

Indicator=1/2*100=50%

**Indicator 310: Periodic reporting of M&E data to HCHI Secretariat by the Health Deputy of MoHME**

The request to the Health Deputy for cooperation in the implementation of the water evaluation of the MS package had not been made by HCHI.

**Indicator 311: Periodic reporting of M&E data to HCHI Secretariat by the Deputy of Treatment of the MoHME**

The request to the Deputy of Treatment for cooperation in the implementation of the evaluation of the revision of the MS package was not made by HCHI .

**Indicator 312 : Periodic reporting of M&E data to HCHI Secretariat by health insurance agencies**

The request for information on the performance of the basic insurance agencies of MS package interventions was sent to the members of the HCHI by the secretariat (the first follow-up letter was also sent).

Social Insurance Organization: No response to the letter, no data submission.

Indicator=0/2*100=0%

Health Insurance Organization: two stages of replying to the letter, two stages of sending data.

Indicator=2/2*100=100%

Armed Forces Treatment Services Organization: No response to the letter, no data submission.

Indicator=0/2*100=0%

**Indicator 313: Periodic reporting of M&E data to HCHI Secretariat by Iran FDA**

A request regarding the state of production and import of new and modified medicines in the revised MS service package was sent to the Iran FDA by HCHI, and a response was received.

Indicator=1/1*100=100%

#### IV. Disease control performance indicators

**Indicator 401: Changes in service availability at hospitals, pharmacies and diagnostic & treatment centers after implementation of HIBP revision**

Trends in the consumption of drugs used to treat MS after the new service packages were adopted are shown in figures S1 to S6 below. As expected, the number of MS patients receiving disinvested drugs (Rebif, Betaferon, Extavia, Cinnovex, Avonex; ) since March 2021, and the number of patients receiving newly covered drugs (Actovex, Ocrelizumab) have increased.

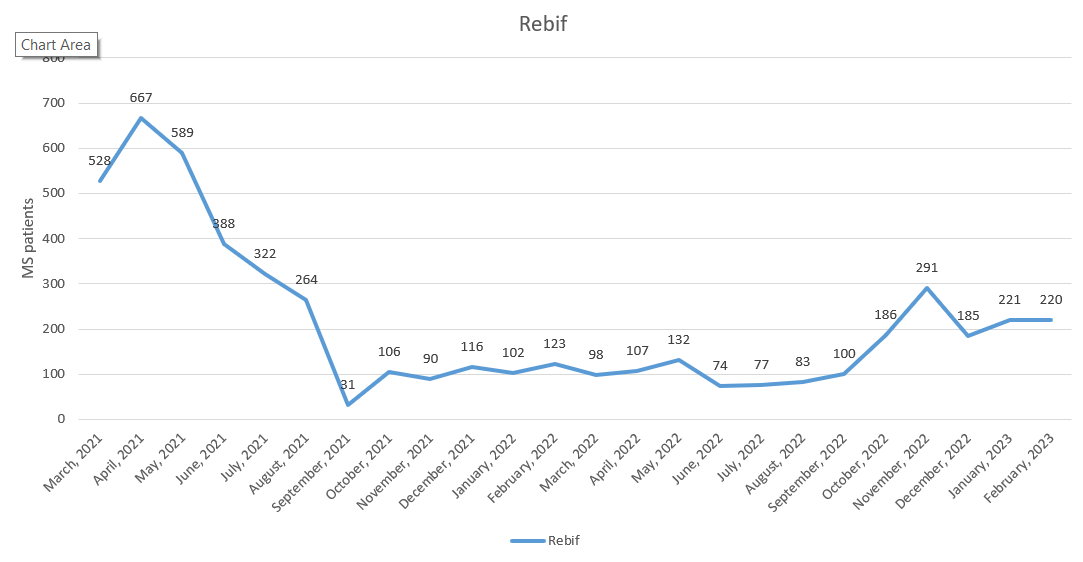

Figure S1: Number of MS patients receiving Rebif medication over time

Rebif was one of the low-value drugs considered eligible for disinvestment. As expected, Rebif utilization decreased over time after an increase in the level of co-payment in March 2021: from more than 500 patients per month to 220 almost two years later.

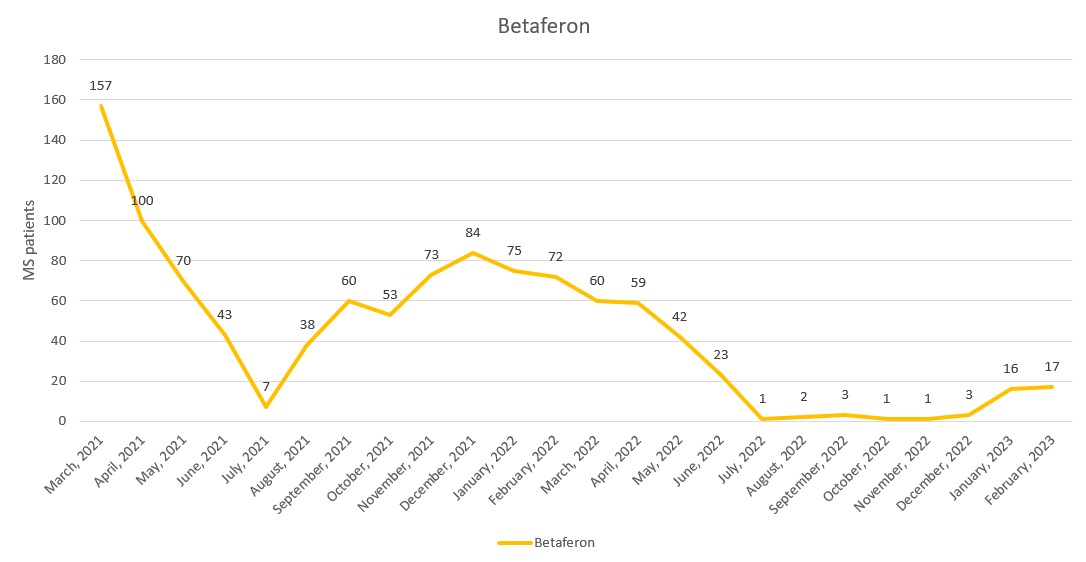

Figure S2: Number of MS patients receiving Betaferon over time

Betaferon was one of the identified low-value products, with decreased utilization over time: from 157 patients in March 2021 to a fraction of that number almost two years later.

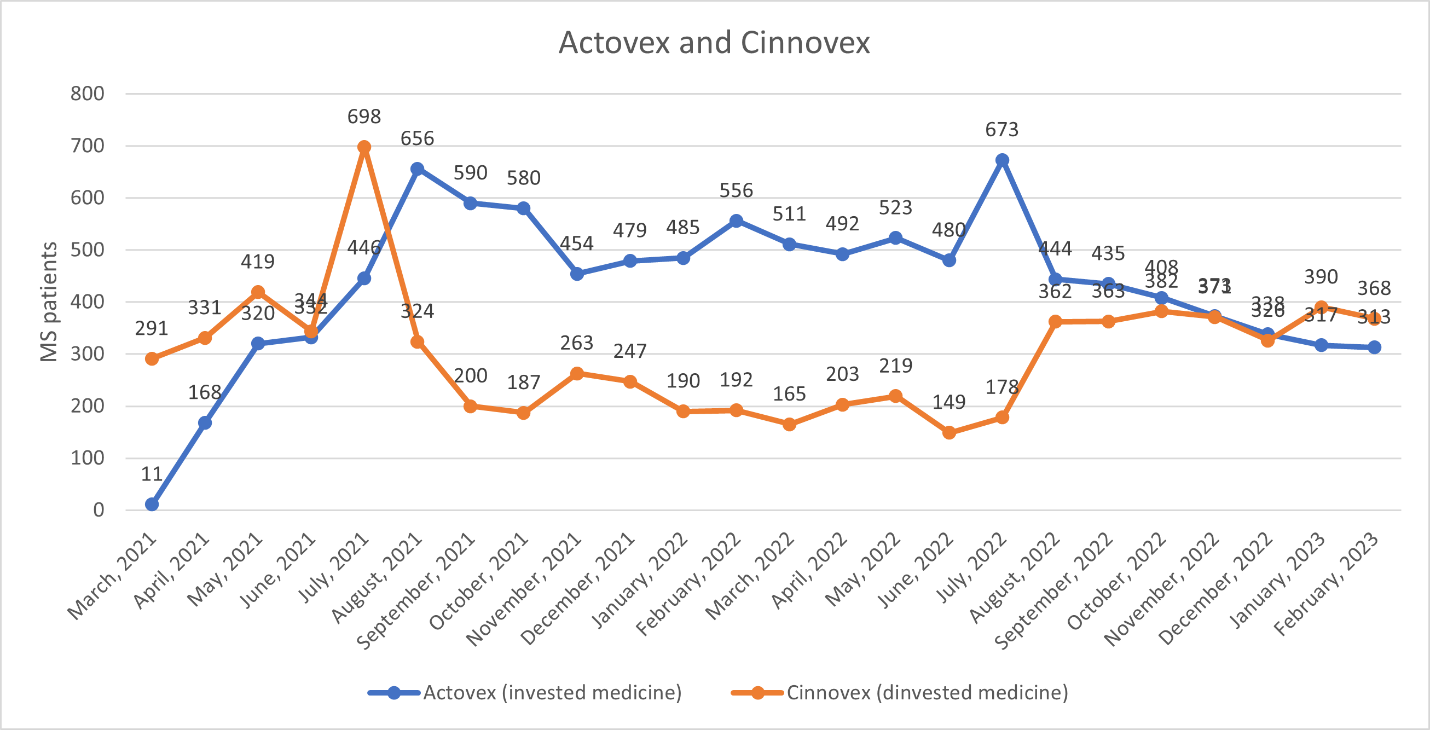

Figure S3: Numbers of MS patients receiving Actovex and Cinnovex over time

It was expected that the number of patients receiving Cinnovex would decrease due to the newly covered cheaper biosimilar (Actovex) while with technical problems of producing Actovex, Cinnovex utilization made up its market share ( more than 350 patients per month).

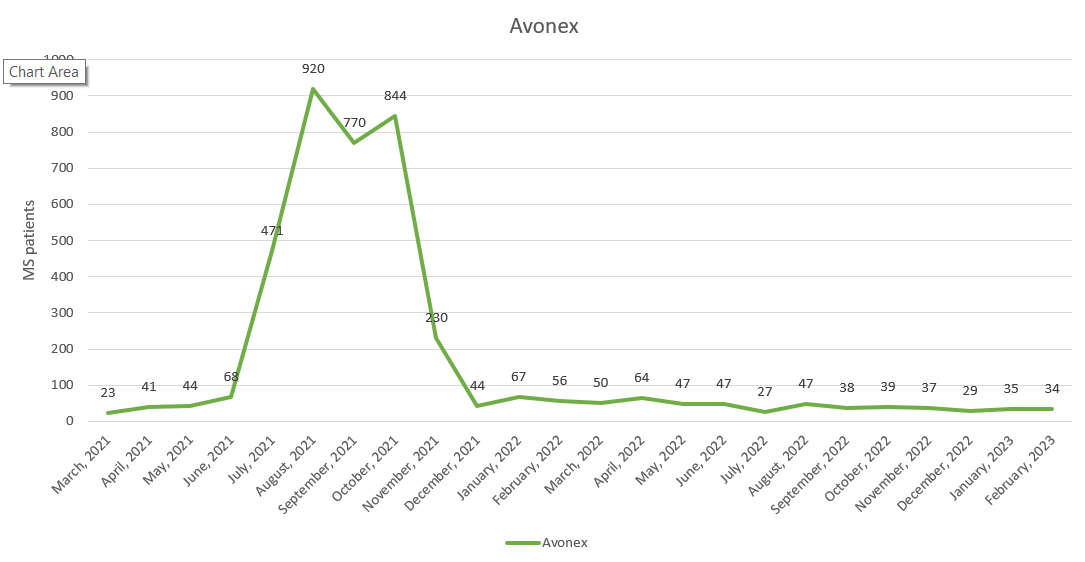

Figure S4: Number of MS patients receiving Avonex (disinvested medicine) over time

We expected patients receiving Avonex would decrease due to the increase in co-payment in March 2021; however, we observed a fairly steady pattern, with a peak in utilization in July/August 2021.

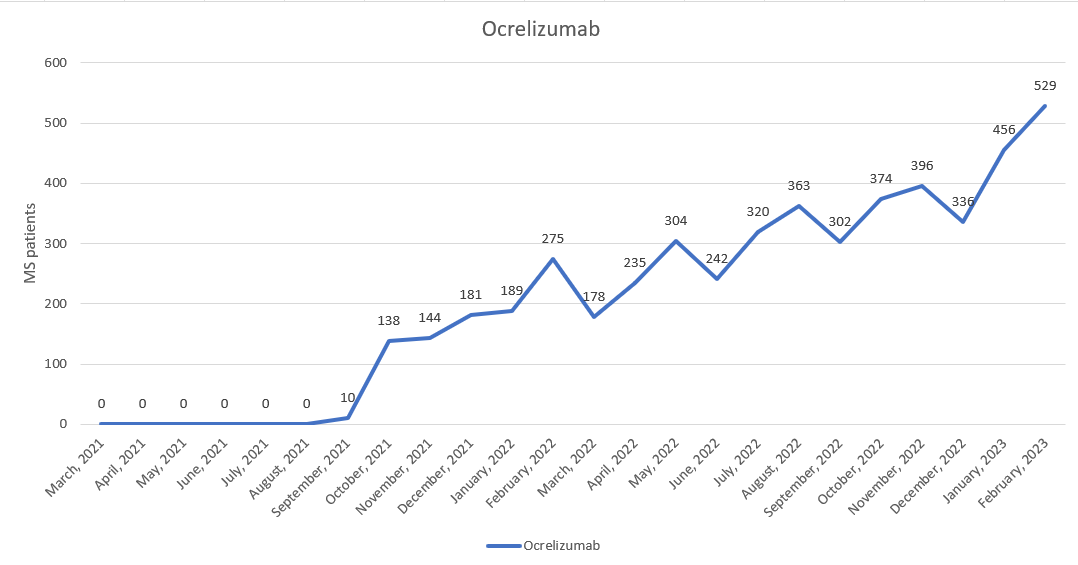

Figure S5: Number of MS patients receiving Ocrelizumab over time (previously not covered in the MS HIBP)

Ocrelizumab is a newly covered medicine, of which the utilization could have been expected to increase over time. Figure S5 actually shows an increasing utilization pattern over time.

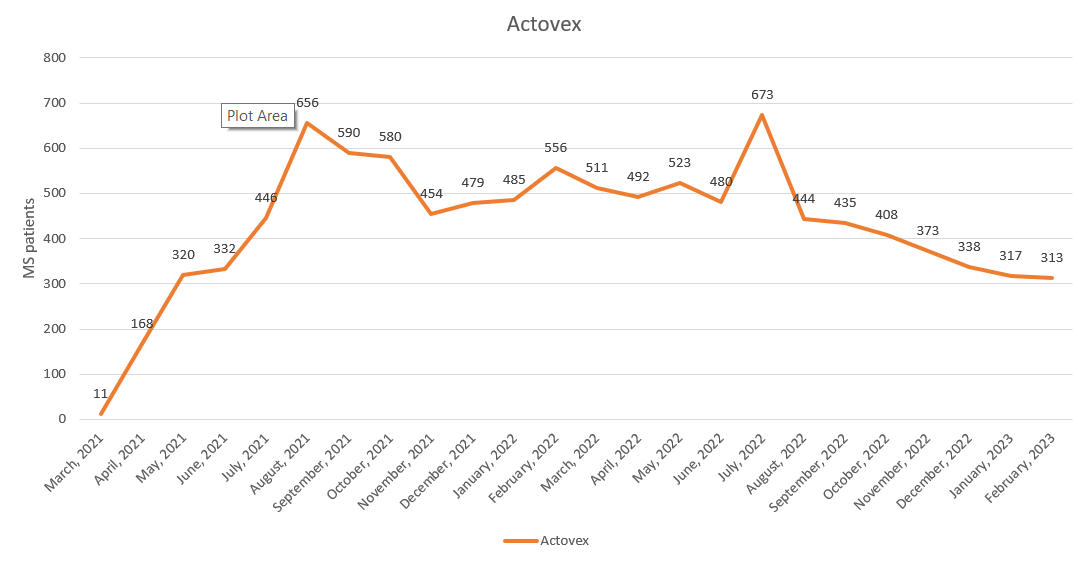

Figure S6: Number of MS patients receiving Actovex over time

Initially, the use of Actovex increased, as expected, after co-payment was reduced. This was followed by an almost steady gradual decrease, which can be attributed to limitations in availability due to technical difficulties in production.

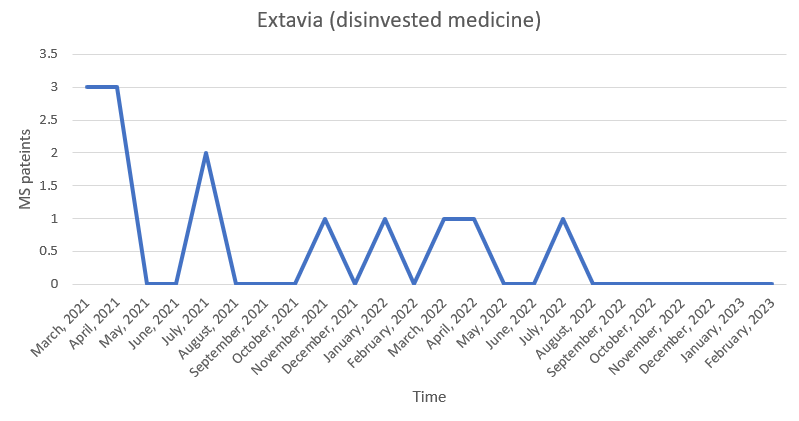

Figure S7: Number of MS patients receiving Extavia over time

Very few patients received Extavia; there were none since August 2022.

**Indicator 402: Changes in doctors’ prescriptions pattern after HIBP revision**

As expected, physician prescriptions in disinvested drugs decreased and covered drugs increased.

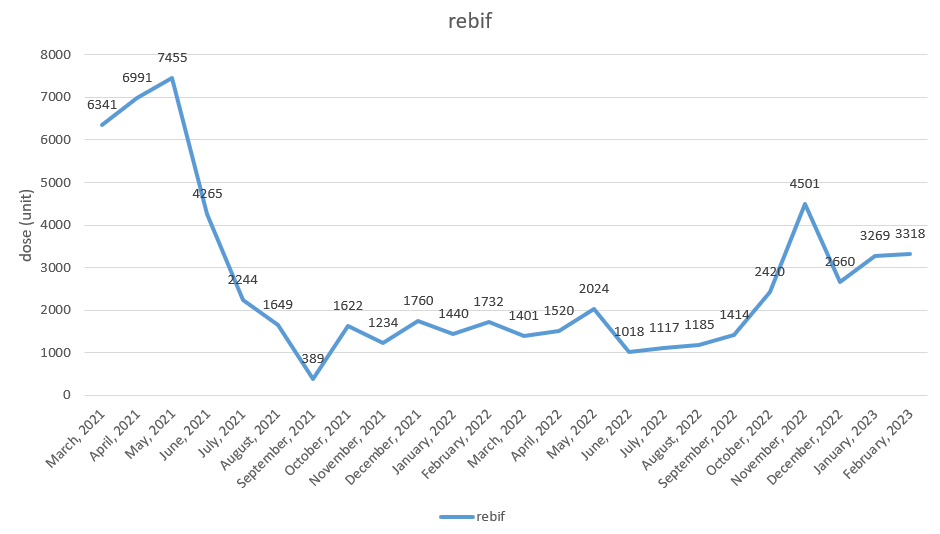

Figure S8: Number of doses of Rebif prescribed by Iranian neurologists over time

As expected, Rebif reimbursement decreased over time after an increase in the level of co-payment in March 2021: from more than 6000 doses per month to about half of that almost two years later.

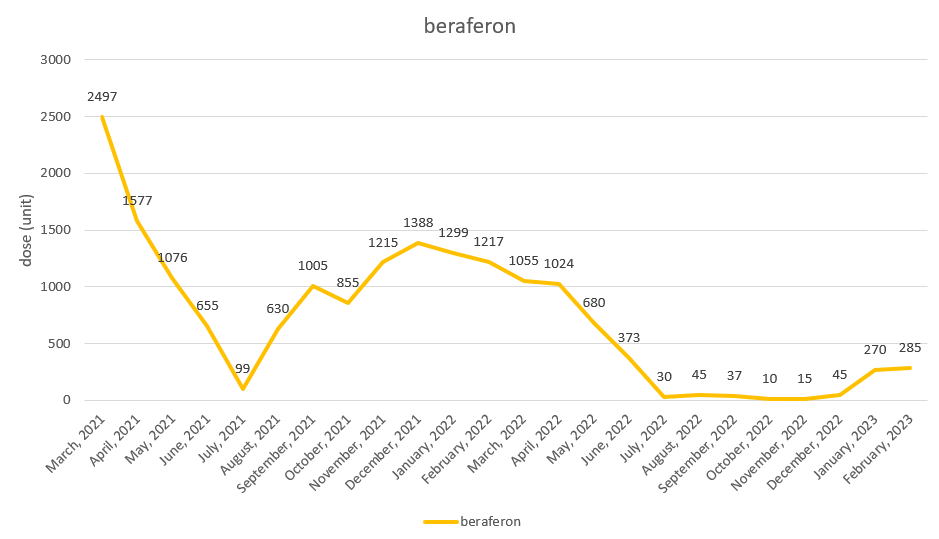

Figure S9: Number of doses of Betaferon prescribed by Iranian neurologists over time

Betaferon was one of the identified low-value medicines, with decreased utilization over time: from around 2500 doses in March 2021 to less than 300 doses per month almost two years later.

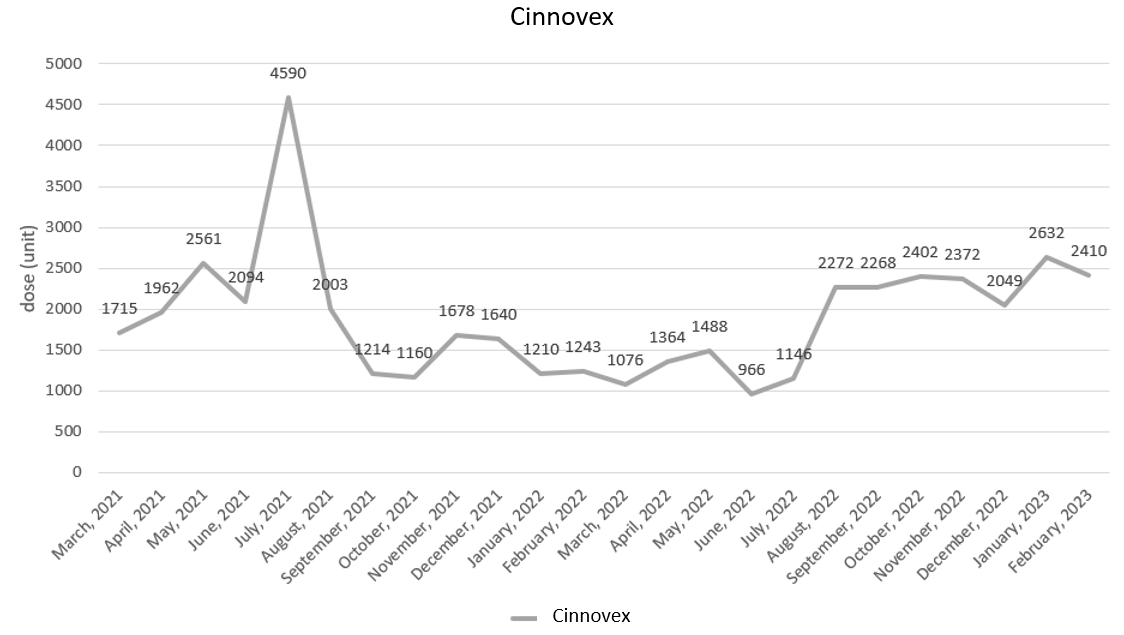

Figure S10: Number of doses of CInnovex prescribed by Iranian neurologists over time

It was expected that the reimbursement of Cinnovex by health insurance agencies would decrease due to the newly covered biosimilar (Actovex – which is cheaper); but due to technical issues with the production of Actovex, Cinnovex utilization regained its market share in the second half of 2022.

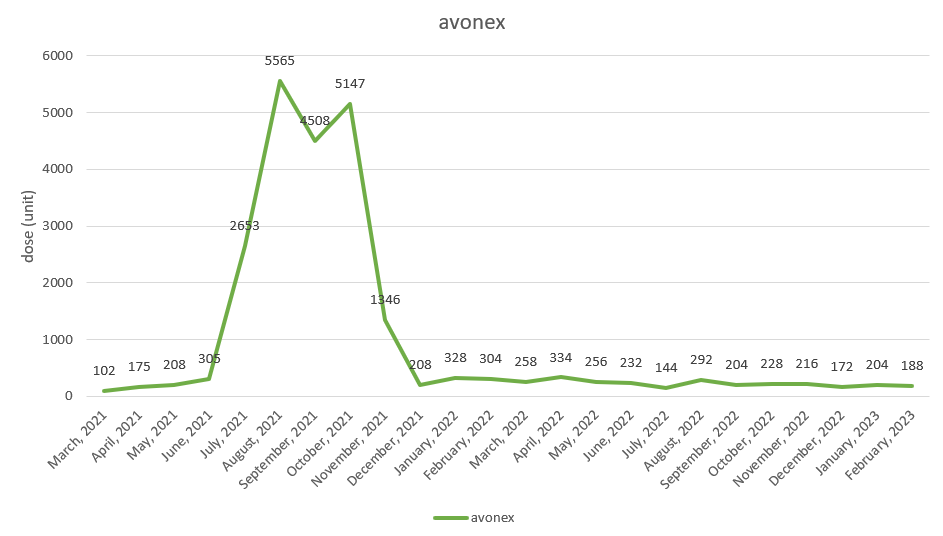

Figure S11: Number of doses of Avonex prescribed by Iranian neurologists over time

We expected the reimbursement of Avonex to decrease following the increase in co-payment; but outside a peak in the second half of 2021, which may be attributed to Avonex importation policies, the pattern is rather steady.

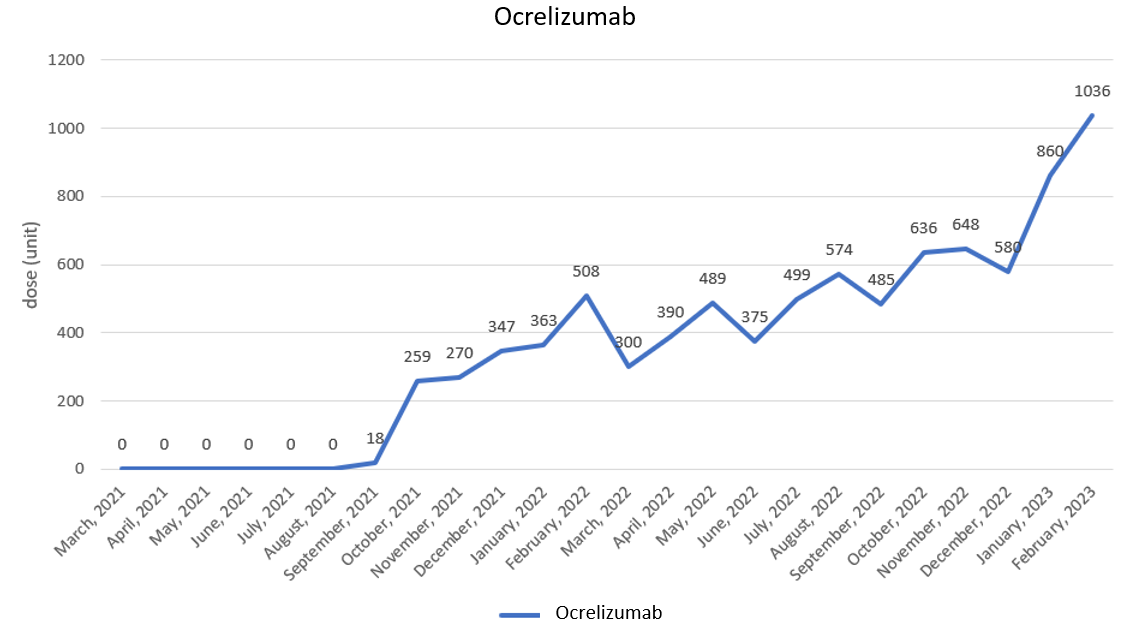

Figure S12: Number of doses of Ocrelizumab prescribed by Iranian neurologists over time

Ocrelizumab is a newly covered medicine; its reimbursement level increased over time, as expected.

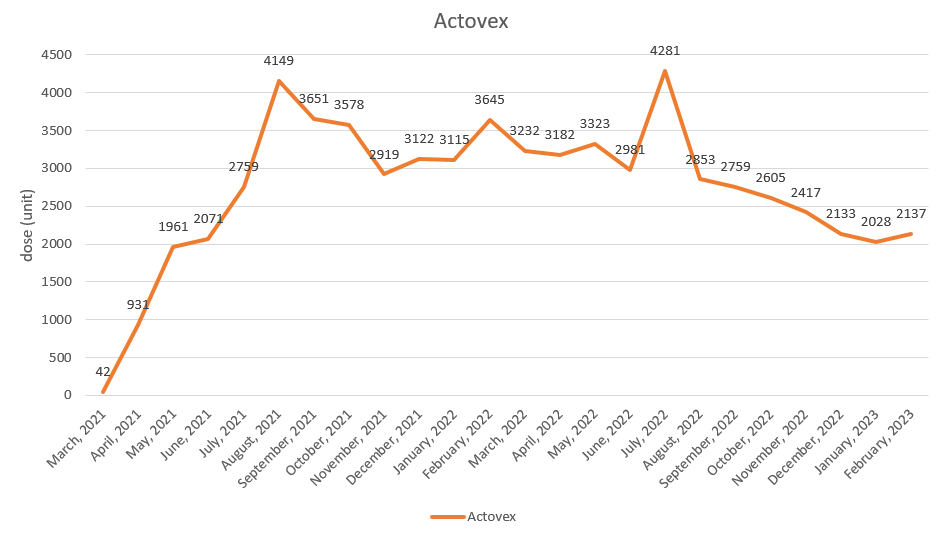

Figure S13: Number of doses of Actovex prescribed by Iranian neurologists over time

As expected, the reimbursement of Actovex initially increased sharply after co-payment was reduced. The gradual decrease from August 2021 onwards is attributed to production problems.

**Indicator 403: Change in quality of life of patients with index condition after implementation of HIBP revision**

This indicator will be monitored from year 3 onwards after the revision of the MS package.

**Indicator 404: Change in morbidity of patients with index condition after implementation of HIBP revision**

As for 403.

**Indicator 405: Change in mortality of patients with index condition after implementation of HIBP revision**

As for 403 and 404.

#### V. Financial implications indicators

**Indicator 501: Change in OOP following HIBP revision**

Indicator 501 illustrates financial trends from March 2021 onwards, showing a drop in out-of-pocket expenses from over 20% to below 10%, while the share of costs covered by social health insurance rose from 75% to 94%.

**Indicator 502: Change in MoHME budget following HIBP revision**

This indicator could not be calculated at this time. However, according to an interview with a senior officer in the treatment department, the new implementation of the MS package did not cause any major change in the health ministry’s budget.

**Indicator 503: Change in health insurance agencies’ expenditure following HIBP revision**

The figure and the explanations are moved to the main text.

**Indicator 504: Time interval (in months) between financial claims by healthcare providers and reimbursement by health insurance agencies**

The amount of change in this indicator could not be calculated at this time. However, according to the interview with the relevant expert in the vice-president of treatment, implementation of the revised MS package did not cause further delay in insurance reimbursement.

**Indicator 505: Change in financial sustainability of health insurance agencies following HIBP revision**

The increase in the resources of Iran's health insurance agency was higher than the amount considered and determined by the secretariat on an annual basis (20% increase in drug prices in 2021 and 20% increase in annual drug prices in 2022). Therefore, the financial sustainability of health insurance agencies was not affected.

**Indicator 506: Change in FRP following HIBP revision**

After the implementation of the revision of the MS insurance package, 1102 patients or nearly 2% of all MS patients had incurred expenses higher than 3 million Rials per month, an amount which may be labelled as ‘catastrophic’ as it may cause household impoverishment.

| Table S1. Changes in FRP after MS service package revision | |
| --- | --- |
| Number (%) | Classification of patients |
| 1102 (1.9) | Patients with drug costs higher than 10 US dollars per month |
| 57950 (98) | Patients with drug costs less than than 10 US dollars per month |
| 59052 (100) | All patients |

**Indicator 507: Changes in local production and importation of pharmaceuticals following HIBP revision**

The change in the production of MS drugs that were affected by the revision of the MS package was in accordance with the expectations of the beneficiaries, and the said drugs were produced and provided to patients through the pharmacy. The importation of alemtuzumab was delayed due to non-cooperation of the foreign supplier. Therefore, the rate of performance in this area was considered 70%.

Table S2. Summary of MS package review on financial implication

| ID | Weight of indicator within its category (%) | Preliminary results of the MS package (%) | Results of revision of the MS package (%) |
| --- | --- | --- | --- |
| 501 | 10 | 2 | 0 |
| 502 | 10 | 100 | 10 |
| 503 | 10 | 70 | 7 |
| 503 | 10 | 70 | 7 |
| 503 | 10 | 70 | 7 |
| 504 | 5 | 100 | 5 |
| 504 | 5 | 100 | 5 |
| 504 | 5 | 100 | 5 |
| 505 | 5 | 100 | 5 |
| 505 | 5 | 100 | 5 |
| 505 | 5 | 100 | 5 |
| 506 | 10 | 98 | 10 |
| 507 | 5 | 100 | 5 |
| 507 | 5 | 0 | 0 |
| Total | 100 |  | **76** |

The figure below shows the status of the revision of the MS package in terms of financial performance.

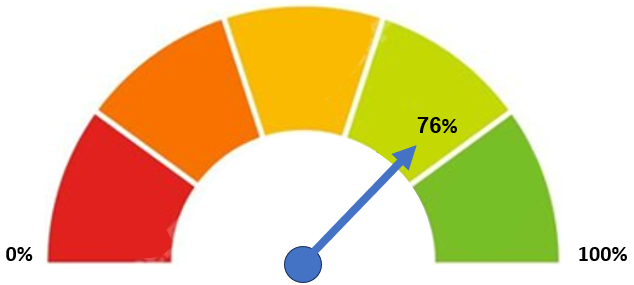

The overall performance of the revision of the MS package is shown in Table S3.

| Table S3. Overall performance of MS services package revision | | | | |
| --- | --- | --- | --- | --- |
|  | Indicators | Indicator category weights (%) | MS package revision function (%) | Weighted performance (%) |
| 1 | Indicators of stakeholder participation | 10 | 94 | 9 |
| 2 | Transparency indicators | 20 | 78 | 16 |
| 3 | Institutionalization indicators | 30 | 80 | 24 |
| 4 | Disease control performance indicators | 16 | 55 | 9 |
| 5 | Financial performance indicators | 24 | 76 | 18 |
|  |  |  |  | 76 |

The figure below shows the overall performance of the MS package review according to the designed monitoring and evaluation framework.

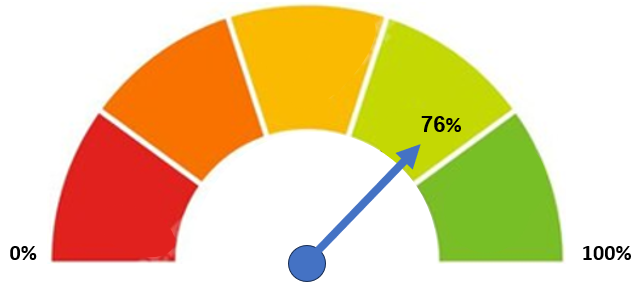
